# Normative control-energy models reveal network mechanisms of neurostimulation response

**DOI:** 10.64898/2026.12.18.26370886

**Authors:** Thushanthya Ahangama, Joseph Bodenheimer, Naej Jean, Caleb Pearson, Christopher Miller, Carol Ulloa, Utku Uysal, Sergio Pequito, Richard Rosch, Arian Ashourvan

## Abstract

Responsive Neurostimulation is an important treatment option for drug-resistant epilepsy, but clinical response varies substantially across patients. In our clinical cohort, 35 of 47 patients were classified as responders, defined as patients with at least a 50% reduction in seizure frequency and an ILAE outcome score of 4 or lower. One possible reason for this variability is that stimulation may differ in how effectively it engages brain regions and networks involved in seizure activity. In this study, we examined whether minimum control energy, estimated using healthy-reference brain dynamics and patient-specific electrode locations, was associated with clinical response to neurostimulation. State-transition models were estimated from resting-state fMRI data in a healthy reference cohort. Patient-specific control input matrices were constructed by mapping implanted electrode contacts to brain parcels in the clinical cohort. Minimum control energy was computed for localized suppression of activity across multiple control horizons using three different stimulation representations. The resulting regional control-energy features were evaluated using cross-validated logistic regression to distinguish responders from non-responders. Responder and non-responder groups showed differences in control-energy distributions. Predictive performance also varied across brain regions and control horizons. The multi-contact representation showed the clearest horizon-dependent predictive pattern, particularly around *T* = 18. At *T* = 18, mean balanced accuracy across ROIs was 0.626 (95% bootstrap CI: 0.499-0.780), compared with a shuffled-label null mean of 0.454. This separation was particularly clear for specificity, although patient-level uncertainty remained substantial. Overall, these findings suggest that control-energy features derived from healthy-reference dynamics may capture network-level associations with neurostimulation response.

**Author summary:** Neurostimulation can reduce seizures in people with drug-resistant epilepsy, but patients differ substantially in how well they respond. We investigated whether this variability may partly depend on where a patient’s implanted stimulation electrodes are located within brain networks. We first estimated typical patterns of brain activity dynamics using resting-state brain imaging from healthy individuals. We then combined these reference dynamics with the locations of stimulation electrodes implanted in patients with epilepsy. Using a mathematical framework known as network control theory, we estimated how much control effort would be needed to suppress activity originating from different brain regions. We found that these control-energy patterns differed between responders and non-responders and depended on both brain region and the modeled control horizon. The strongest and most consistent responder-related patterns were observed when the full configuration of implanted electrode contacts was preserved, whereas simplified parcel-level representations showed weaker effects. The regions associated with response were distributed across multiple brain systems rather than concentrated in a single location. These findings suggest that neurostimulation response may depend on the interaction between an individual’s stimulation access and large-scale brain dynamics, although larger clinical cohorts will be needed to confirm these results.

## Introduction

Epilepsy is increasingly understood as a network disorder in which abnormal activity emerges and propagates through interactions among distributed neural regions rather than remaining confined to a single isolated focus [1, 2]. This has motivated a shift away from purely lesion-centered explanations toward dynamical frameworks that describe how brain states evolve over time and how pathological activity spreads across large-scale networks [1, 3]. However, despite this conceptual progress, treatment remains a major clinical challenge. Anti-seizure medications and resective or ablative surgeries remain the primary treatment options, yet they do not adequately serve all patients [4, 5]. Medications may fail to achieve seizure freedom [6], and surgery is often constrained by functional and anatomical boundaries, particularly when seizures reflect distributed network dysfunction rather than a discrete, resectable focus [7, 8]. These limitations have driven growing interest in neuromodulatory approaches that seek to modify abnormal activity without depending solely on pharmacology or tissue removal.

Neurostimulation therapies including vagus nerve stimulation (VNS), deep brain stimulation (DBS), and responsive neurostimulation (RNS) have emerged as promising alternatives, working by delivering targeted electrical input to alter neural activity. Their effectiveness, however, varies considerably across patients [9, 10], and the reasons for this variability are not well understood. This implies that outcome depends not only on the anatomical site of stimulation, but on how that input interacts with each patient’s underlying network dynamics. Understanding this interaction requires moving beyond anatomy and into the domain of brain dynamics. From a dynamical-systems standpoint, epilepsy intervention can be framed as a state-transition problem: the relevant question is not simply where stimulation is applied, but whether it can drive the brain away from pathological or seizure-prone states and toward more stable activity patterns [11–13]. Network control theory offers a natural framework here, treating the brain as a dynamical system and stimulation as an external input, enabling the estimation of the control effort required to bring about a desired state transition [14–16]. In epilepsy specifically, control-theoretic models built on patient structural connectivity have been shown to predict how direct intracranial stimulation propagates through the brain and reconfigures functional interactions [17, 18], and the controllability of seizure networks has been shown to evolve over the course of a seizure [13], motivating control energy as a candidate feature for relating stimulation access to outcome. However, unlike structural-connectivity-based approaches, which use anatomical connections to construct dynamical models, resting-state fMRI provides time-resolved signals from which state-transition dynamics can be estimated. Therefore, in this study, we used resting-state fMRI to estimate the temporal evolution of regional brain activity rather than deriving the transition matrix from structural connectivity.

Applying this framework in a clinical context raises a practical challenge, as patient-specific resting-state fMRI data are not routinely collected as part of clinical care. Fully patient-specific dynamical models may capture individual-specific structure, but they can also be sensitive to noise and may complicate cross-subject comparisons [12,14]. To address these limitations, the present study estimated state-transition matrices from a healthy reference cohort and used these matrices as common background dynamics [19, 20]. Patient specificity was then introduced through the control input matrix, which encoded each individual’s stimulation access based on implanted electrode locations. This design parallels the use of normative connectomes in lesion network mapping and connectomic neuromodulation, in which group-level reference data are combined with patient-specific lesion or electrode locations to explain symptoms and predict outcomes [21, 22]. Thus, the framework combined healthy-reference brain dynamics with patient-specific stimulation to evaluate whether control-energy features were associated with clinical response.

We used a stylized localized-suppression task in which activity initialized in a single ROI was driven to zero under healthy-reference linear dynamics. This formulation provides an interpretable measure of regional suppressibility: the energy required for a patient’s stimulation access pattern to suppress localized activity in each brain region over a specified control horizon. Within the epilepsy context, this measure was used as a proxy for how effectively implanted stimulation contacts may access and modulate regions embedded in seizure-relevant brain networks, rather than as a direct biophysical model of seizure dynamics.

Building on this framework, the present study examined whether minimum control energy was associated with neurostimulation response in epilepsy in patients implanted with the RNS device. Specifically, we evaluated how these associations varied across brain regions, control horizons, and different representations of patient-specific stimulation access. We hypothesized that responder-related control-energy patterns would vary across both brain regions and control horizons, and that preserving the full multi-contact stimulation configuration would better preserve subject-specific stimulation information than parcel-level aggregation. In doing so, the study used minimum control energy as an interpretable network-level feature for exploring variability in neurostimulation response across patients.

## Materials and methods

This section describes the overall methodological framework used in this study. In summary, healthy-reference whole-brain dynamical models were first estimated from resting-state fMRI data derived from healthy subjects. Patient-specific electrode contact information from the clinical epilepsy cohort was then mapped to atlas parcels to define subject-specific stimulation input structure. These two components were combined within a network control framework to compute minimum control energy features, which were subsequently analyzed in relation to clinical responder status. Fig 1 provides a schematic overview of the complete workflow. The brain illustrations, matrices, and plots are representative visualizations and do not show actual study data or results.

**Fig 1.**
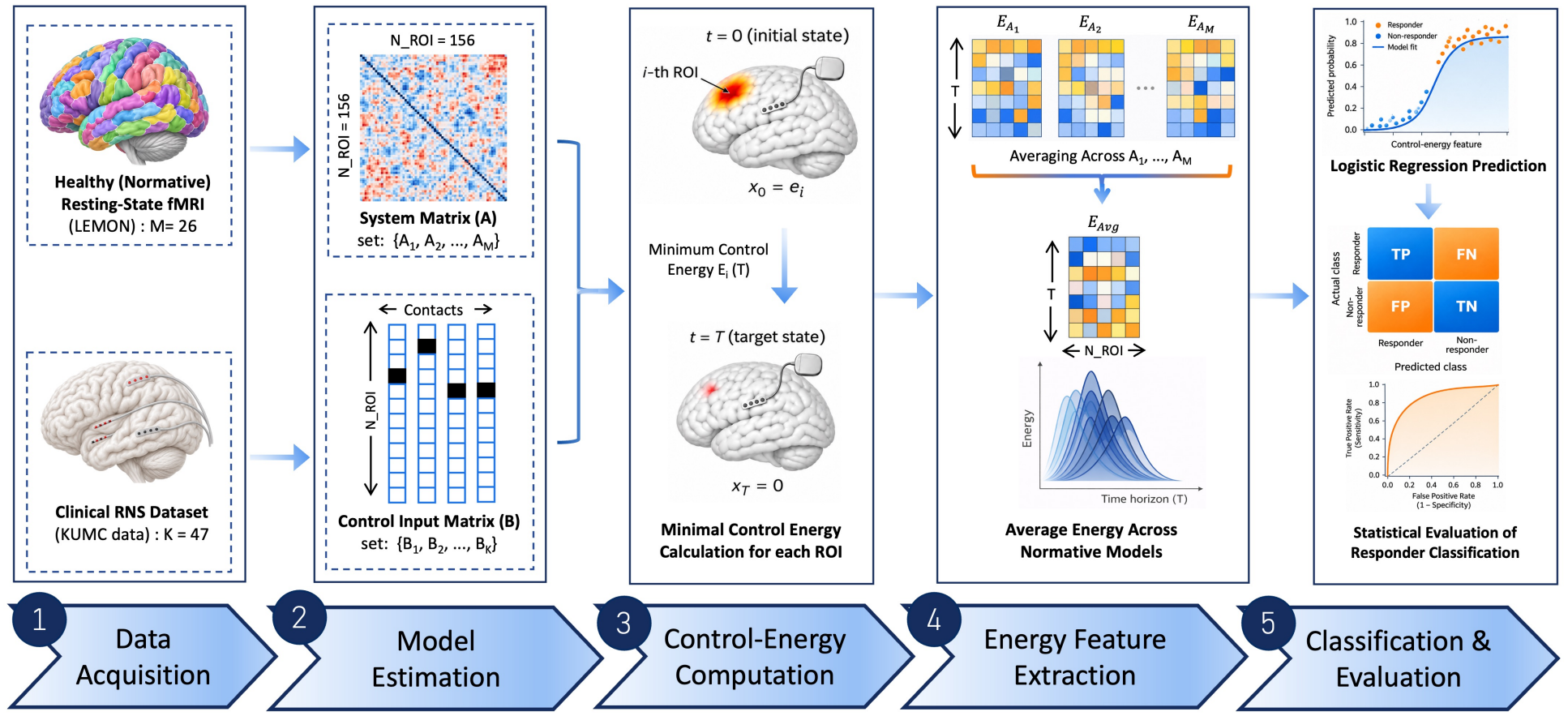
Overview of the analysis pipeline. Healthy-reference resting-state fMRI data were used to estimate a set of state-transition matrices {*A*_1_, *A*_2_, …, *A*_*M*_}, while patient electrode mappings were used to construct subject-specific control input matrices {*B*_1_, *B*_2_, …, *B*_*K*_}. These were combined to compute minimum control energy *E*_*i*_(*T*), required to suppress localized activity in *ROI*(*i*) over control horizon *T*. The resulting energy features were averaged across healthy-reference models for each patient, ROI, and control horizon. These features were then evaluated using cross-validated logistic regression to distinguish responders from non-responders.

### Datasets

The healthy-reference resting-state fMRI data were obtained from the MPI-Leipzig Mind-Brain-Body dataset, which includes two partially overlapping protocols: Leipzig Mind-Body-Brain Interactions (LEMON) and Neuroanatomy and Connectivity (N&C) [19, 20]. Initially, 60 participants from the N&C protocol who had completed the Five Facet Mindfulness Questionnaire (FFMQ) were considered. Of these, 26 had also participated in the LEMON protocol. Resting-state fMRI data from the LEMON sessions of these 26 participants were used to estimate the healthy-reference dynamics in the present study. These data had been preprocessed using fMRIPrep and postprocessed using XCP-D [23, 24]. The data were represented at the region-of-interest (ROI) level using a 156-parcel whole-brain atlas that included cortical and subcortical structures.

Clinical stimulation geometry and outcome labels were obtained from a separate epilepsy dataset collected from the University of Kansas Medical Center. The clinical cohort included 47 patients implanted with RNS device. After applying an 8 mm contact-to-parcel assignment rule, 324 contacts were retained across the cohort. Among the 47 patients, 35 were classified as responders, defined as having a ≥ 50% reduction in seizure frequency and an ILAE outcome score of 4 or lower, and 12 were classified as non-responders. The distribution of ILAE classifications across the patients is summarized in Table 1. The spatial distribution of these retained contacts across the brain is illustrated by the electrode density map shown in Fig 2.

**Fig 2.**
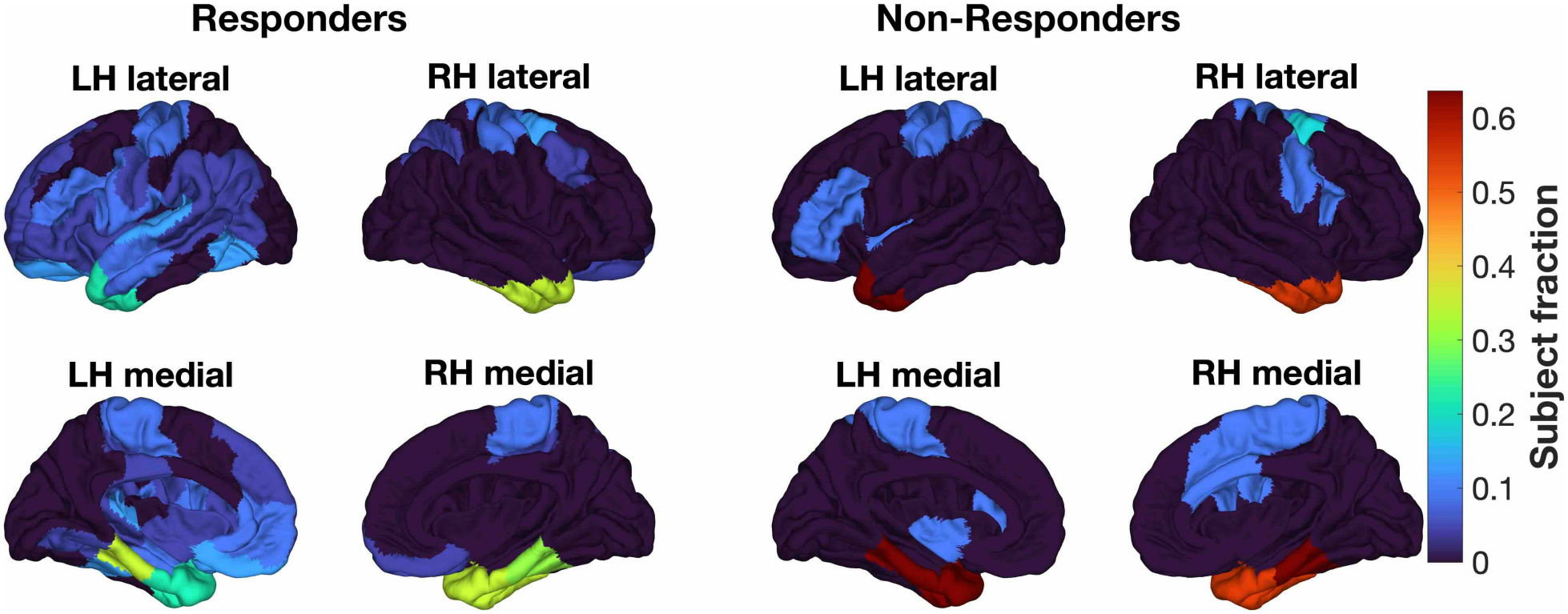
Group-level distribution of implanted electrode contacts across the cortical ROI set. Warmer colors indicate regions with greater electrode coverage across the clinical cohort.

**Table 1.** ILAE classification distribution by cortical versus non-cortical RNS implantation (n = 47).

| **ILAE class** | **1** | **2** | **3** | **4** | **5** | **6** | **Total** |
|---|---|---|---|---|---|---|---|
| Cortical (*n*) | 2 | 3 | 2 | 16 | 10 | 1 | 34 |
| Non-cortical (*n*) | 0 | 2 | 4 | 6 | 1 | 0 | 13 |
| **Total patients (***n***)** | 2 | 5 | 6 | 22 | 11 | 1 | **47** |

Together, these two datasets formed the core design of the study, with healthy-reference fMRI providing a shared estimate of large-scale brain dynamics and clinical data providing the patient-specific stimulation access and outcome labels needed to evaluate control energy as a predictor of treatment response.

### Healthy-reference brain dynamical modeling

Resting-state fMRI activity from the healthy-reference cohort was treated as a time-varying brain state, with each ROI contributing one component of the state vector at each time point. The goal of the healthy-reference dynamical model was to describe how this whole-brain activity pattern evolved from one time point to the next. To provide a simple and interpretable approximation of these dynamics, each subject’s ROI time series was modeled using a linear Gaussian state-space model of the form

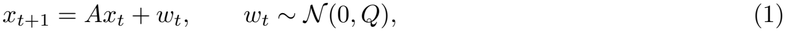

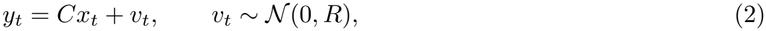

where *x*_*t*_ ∈ ℝ^*N*^ denotes the latent brain state at time *t, y*_*t*_ ∈ ℝ^*N*^ denotes the observed ROI signal, *A* ∈ ℝ^*N×N*^ is the state-transition matrix, and *Q* and *R* are the process and observation noise covariance matrices, respectively. The observation matrix was fixed as *C* = *I*, so that each latent-state component corresponded directly to a measured ROI signal up to observation noise.

Before model estimation, ROI time series were checked for consistency across subjects and standardized within each subject across time by subtracting each ROI’s temporal mean and dividing by its temporal standard deviation. An initial estimate of the transition matrix was obtained using least-squares regression on paired consecutive states. Noise covariance matrices were initialized from the residual structure and regularized by adding a small positive diagonal term to improve numerical stability. These initial estimates were then refined using expectation-maximization with Kalman filtering and Rauch-Tung-Striebel smoothing [25–28].

Because the modeled brain dynamics were required to remain asymptotically stable, the transition matrix was checked after each EM update using its spectral radius,

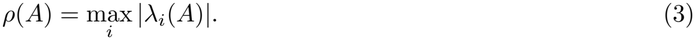

For a discrete-time linear system, asymptotic stability requires the spectral radius of the transition matrix to remain below unity. Consistent with common stabilization practices in network-control analyses of brain dynamics [12], a conservative numerical safeguard was applied during EM estimation: if *ρ*(*A*) ≥ 0.98, the transition matrix was rescaled according to

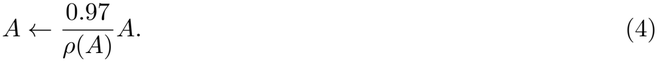

The final estimated transition matrices were all within the asymptotically stable regime, with spectral radii ranging from 0.862 to 0.916; thus, none of the final models approached the stability threshold.

Convergence was assessed using both the change in the transition matrix and the relative change in log-likelihood between consecutive EM iterations. The transition-matrix change was defined as

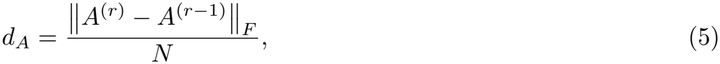

where *r* denotes the EM iteration and ∥ · ∥_*F*_ is the Frobenius norm. The relative change in log-likelihood was defined as

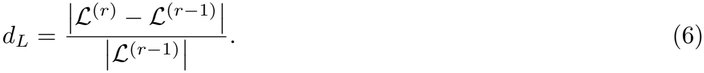

Convergence required *d*_*A*_ *<* 10^−3^ and *d*_*L*_ *<* 5 × 10^−4^ for five consecutive iterations, with no stability projection required during those iterations. After convergence, the final subject-specific transition matrices *Â*^(s)^, where 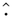 denotes an estimated model parameter and *s* = 1, …, *M* indexes the healthy-reference subjects, were retained as healthy-reference dynamical models. These matrices served as the background dynamics in the subsequent control-energy analysis.

### Construction of patient-specific control matrices

Control input matrices were constructed from the implanted electrode contacts in the KUMC cohort. Their dimensionality and row ordering matched the ROI ordering used in the healthy-reference state-transition matrices, ensuring compatibility between the dynamical and control components of the model. In this framework, stimulation access refers to the set of model input channels available to a given patient, as determined by the spatial locations of their implanted electrode contacts. These inputs were encoded in the patient-specific control matrix *B*^(*K*)^, where nonzero entries indicate the parcels through which stimulation could enter the modeled brain system.

For a given clinical subject *K*, let 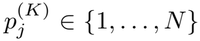 denote the parcel assigned to electrode contact *j*. Three stimulation representations were considered to examine how different representations of stimulation access affected the control-energy estimates. The first was the multi-contact representation, in which each electrode contact was treated as an independent control input and all retained contacts acted together. If subject *K* had *n*_*K*_ retained contacts, the multi-contact control matrix was

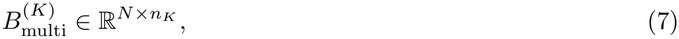

with entries

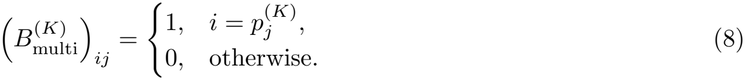

This representation preserved the full implanted contact geometry.

Next, rather than considering all stimulated electrode contacts simultaneously, a parcel-wise single-ROI stimulation representation was derived by reducing the contact configuration to the set of unique stimulated parcels. The set of stimulated parcels for subject *K* was defined as

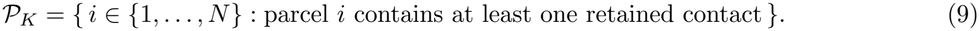

Here, *m*_*K*_ = |*P*_*K*_| denotes the number of unique stimulated parcels for subject *K*.

For each stimulated parcel 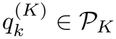, where 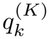 denotes the *k*-th unique stimulated parcel, a single-input control matrix was defined as

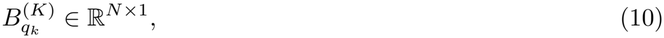

with

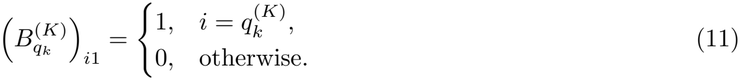

This representation evaluated control energy by assuming that stimulation was applied to one stimulated parcel at a time, rather than to all electrode contacts simultaneously. Here, 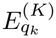 denotes the control energy obtained when only parcel 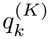 was used as the stimulation input. To summarize the subject-specific effect across all stimulated parcels, two aggregation methods were used.

In the non-weighted representation, energies were averaged equally across stimulated parcels:

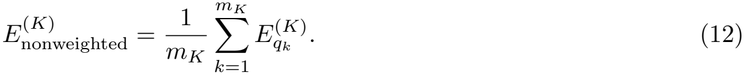

In the weighted representation, each stimulated parcel was weighted by the number of retained contacts assigned to that parcel. Specifically, 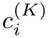 was defined as

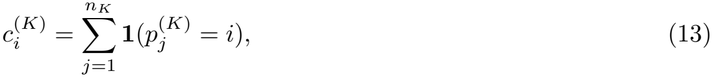

where 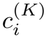 denotes the number of retained contacts assigned to parcel *i*. The weighted energy was then calculated as

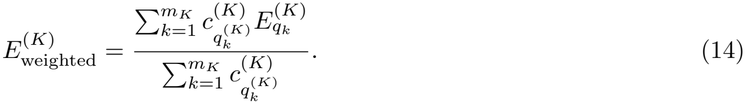

In this expression, 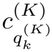 is the number of contacts assigned to the stimulated parcel 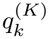, and the denominator normalizes the weighted sum by the total number of retained contacts across the stimulated parcels.

Together, these three representations provided complementary views of stimulation access: (i) full contact-level access, (ii) equal parcel-level averaging, and (iii) parcel-level averaging weighted by contact density.

### Minimum control energy formulation

For a given healthy-reference transition matrix *Â*^(s)^ and patient-specific control matrix *B*^(*K*)^, control analysis was carried out using the discrete-time controlled linear system,

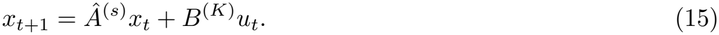

The control horizon *T* denotes the number of discrete model steps over which the control problem was solved. Accordingly, the state trajectory was defined over *t* = 0, …, *T*, with control inputs applied over *t* = 0, …, *T* − 1. Because the state-transition matrices were estimated from resting-state fMRI time series, *T* should be interpreted as a model-internal control horizon rather than as a direct clinical stimulation duration. For a fixed control horizon *T*, the minimum control energy was defined as the smallest total input magnitude required to drive the system from an initial state *x*_0_ to a target state *x*_*T*_ :

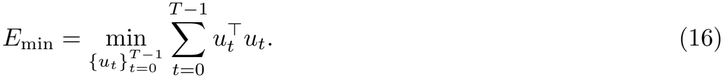

The analysis was performed under a localized-suppression setting. For each ROI *i* ∈ {1, …, *N*}, the initial state was defined as a one-hot vector

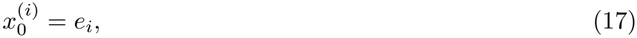

so that only ROI *i* was active initially, while all other ROIs were zero. The target state was defined as

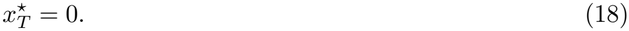

Thus, for each ROI, the control task was to suppress localized activity to zero within the selected horizon. This localized-suppression task was used as a simplified control-theoretic probe rather than a direct model of seizure activity. The one-hot initial condition allowed each ROI to be queried independently, and the zero target represented suppression of localized regional activity. Therefore, the resulting energy values should be interpreted as relative measures of how efficiently a given stimulation configuration can control activity originating from each ROI under the reference dynamics, rather than as estimates of the physical energy required to terminate a seizure.

For a controllable system, the corresponding minimum energy has the closed-form expression

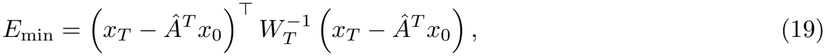

where

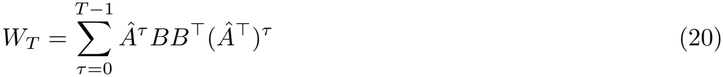

is the finite-horizon controllability Gramian. In the numerical implementation, a small ridge regularization term of 10^−8^*I* was added to the controllability Gramian to improve numerical stability.

For each clinical stimulation configuration *B*, minimum control energy was computed across all ROIs, all healthy-reference transition matrices, and control horizons *T* = 1, …, 50. Let 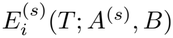 denote the energy for ROI *i* under healthy-reference subject *s*. Group-level summaries across healthy-reference subjects were then computed as

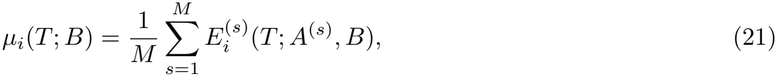

where *M* denotes the number of healthy-reference subjects, and *µ*_*i*_(*T*; *B*) represents the average control energy required to suppress activity from ROI *i* at horizon *T* for a given stimulation configuration *B*, averaged across all healthy-reference transition matrices. This procedure yielded ROI-wise suppression-energy profiles for each stimulation representation and each control horizon.

### Prediction of responder status

To test whether control-energy features were associated with treatment outcomes, logistic regression was used to predict responder status. Clinical outcome for subject *K* was represented as a binary variable *y*_*K*_ ∈ {0, 1}, where *y*_*K*_ = 1 indicated a responder and *y*_*K*_ = 0 indicated a non-responder. Each ROI was tested separately. For a given ROI *i* and control horizon *T*, the probability of response was modeled as

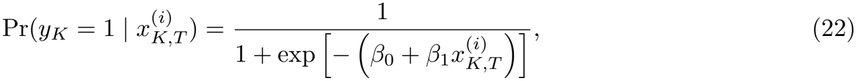

where 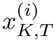 denotes the control-energy feature for subject *K*, horizon *T*, and ROI *i*.

Before model fitting, predictor values were standardized using statistics computed from the training set only. To reduce instability due to quasi-separation or complete separation, logistic regression models were fit using ridge regularization. Specifically, the coefficient vector was estimated by minimizing the penalized negative log-likelihood

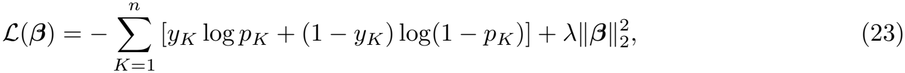

where *n* is the number of clinical subjects in the training set, *y*_*K*_ ∈ {0, 1} is the observed outcome label for subject *K*, and *p*_*K*_ is the model-estimated probability that subject *K* is a responder. The vector ***β*** contains the fitted logistic regression coefficients, and *λ* controls the strength of the ridge penalty. A fixed value of *λ* = 1.0 was used after predictor standardization, with the goal of stabilizing coefficient estimation rather than tuning model performance.

Model performance was evaluated using both threshold-free and threshold-dependent measures. AUC was included as a threshold-free measure to assess whether model scores separated responders from non-responders independently of a selected decision threshold. Because the main inferential analyses in this study focused on patient-level bootstrap uncertainty and label-shuffle null comparisons for class-specific prediction behavior, balanced accuracy, sensitivity, and specificity were used as the primary reported metrics for the ROI-wise bootstrap and null analyses. For these threshold-dependent measures, predicted response probabilities were converted to class labels using a fixed 0.5 decision threshold.

For spatial interpretation, we used a dual-pass criterion in which an ROI–*T* pair was retained only if both sensitivity and specificity exceeded 0.5. This criterion was used to identify candidate regions whose threshold-dependent predictions were not driven entirely by one outcome group.

To estimate out-of-sample performance, two validation strategies were used. First, leave-one-out cross-validation (LOOCV) was performed to evaluate prediction when each subject was held out in turn. Second, stratified 5-fold cross-validation (CV5) was used as an additional validation approach while preserving the responder/non-responder class balance across folds. The full predictive analysis was repeated across control horizons *T* = 1, …, 50, producing ROI × *T* performance maps and horizon-wise summary measures.

In addition to the ROI-wise analyses, a whole-brain prediction analysis was performed using ridge-regularized logistic regression. This analysis tested whether the distributed pattern of control energy across the full brain contained responder-related information beyond individual ROI effects. All ROI-level control-energy values were included simultaneously as predictors. For subject *K*, stimulation representation *B*, and control horizon *T*, the whole-brain feature vector was defined as

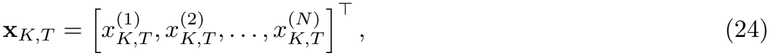

where *N* = 156 is the number of atlas parcels and 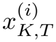 denotes the average control energy for ROI *i*. The probability of response was then modeled as

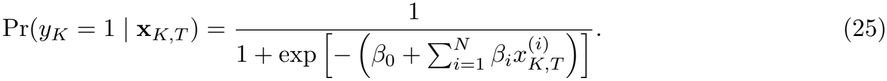

Because the whole-brain model included a relatively large number of predictors compared with the number of clinical subjects, L2 regularization was used to stabilize coefficient estimation and reduce overfitting [29]. The goal of this whole-brain model was to test whether the joint multivariate pattern of control energy across all ROIs contained responder-related information beyond the single-ROI analyses.

For the whole-brain models, energy values were first log-transformed to reduce the influence of large energy values. Features were then standardized using the training set only, and the same transformation was applied to the held-out test set. For each stimulation representation and control horizon, stratified repeated train/test evaluations were performed. In each repeat, 28 responders and 9 non-responders were randomly selected for training, and the remaining subjects were held out for testing. This procedure was repeated 100 times for each stimulation representation and control horizon. Whole-brain model performance was summarized across repeated splits using accuracy, balanced accuracy, AUC, sensitivity, specificity, and 95% intervals across repeated evaluations.

These repeated-evaluation summaries were used to assess the stability of model performance across different train/test partitions. The resulting intervals, therefore, quantify variation across repeated evaluations rather than uncertainty over the clinical population. To estimate patient-level uncertainty, we additionally performed patient-level bootstrap resampling and a label-shuffle null analysis for every ROI, control horizon, and stimulation representation.

For each stimulation representation, out-of-fold prediction probabilities were first obtained using the original clinical labels. Bootstrap confidence intervals were then computed by resampling patients with replacement within responder and non-responder groups, preserving the original class balance. For each bootstrap sample, balanced accuracy, sensitivity, and specificity were recomputed for every ROI–*T* combination.

In the label-shuffle analysis, out-of-fold predictions from the original-label models were kept fixed, while clinical outcome labels were repeatedly reassigned in a class-preserving manner. This generated a null distribution of balanced accuracy, sensitivity, and specificity for every ROI–*T* combination while preserving the original responder/non-responder class balance. Empirical *p*-values were computed by comparing the observed metric value with the corresponding label-shuffled null distribution. This analysis was performed separately for each stimulation representation.

For horizon-wise ROI-averaged analyses, empirical *p*-values were corrected across the tested control horizons using false discovery rate correction and a max-statistic correction across horizons. The max-statistic correction compared each observed horizon-wise result against a null distribution formed by taking the maximum shuffled-label performance across all tested horizons for each shuffle iteration. For ROI-wise spatial analyses, false discovery rate correction was applied across ROI–*T* tests within each stimulation representation.

## Results

The minimum-energy analysis produced structured ROI-wise suppression-energy profiles that varied across stimulation representations and control horizons. These energy-derived features were then used to test whether responder status could be predicted from control-energy structure. The results, therefore, proceed from energy organization itself to its association with treatment outcome.

### Responder versus non-responder differences

To visualize group differences, energy difference brain maps were computed by subtracting averaged responder energy from averaged non-responder energy. Positive values, therefore, indicate regions where non-responders required higher control energy than responders. Fig 3 shows these group differences at *T* = 18, which was identified as a control horizon with relatively high and stable performance in predicting clinical responder status, particularly for the multi-contact representation.

**Fig 3.**
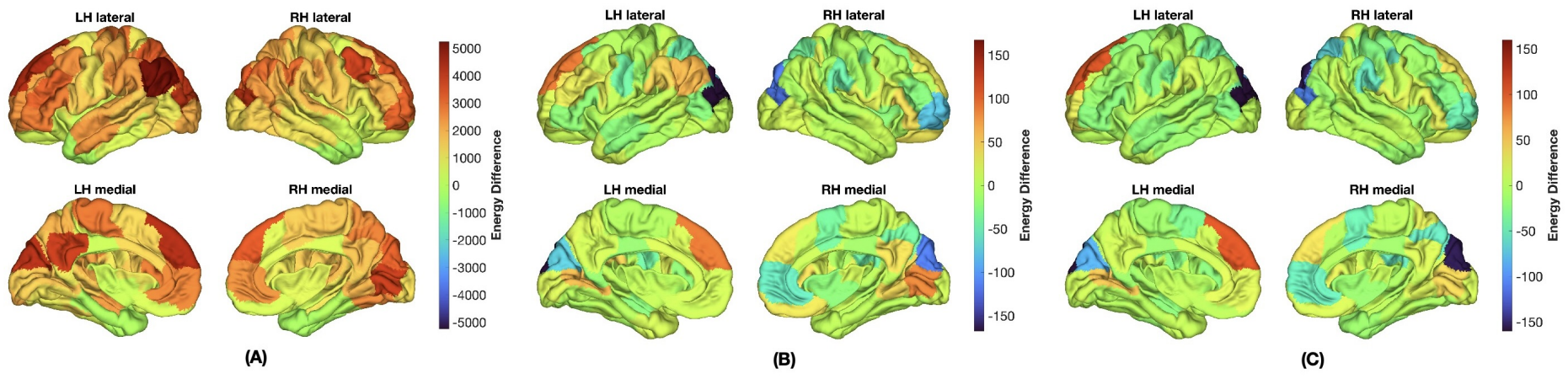
Difference maps of group-averaged minimum control energy at control horizon *T* = 18. Responder control energy was subtracted from non-responder control energy for the three stimulation representations. A: Multi-contact. B: Weighted. C: Non-weighted. Positive values indicate relatively higher energy in non-responders, whereas negative values indicate relatively higher energy in responders.

The group contrast energy maps revealed clear regional differences in magnitude. In the multi-contact representation, non-responders exhibited higher control energy across many regions. In contrast, the parcel-level non-weighted and weighted representations altered the overall energy distribution in many ROIs relative to the multi-contact case, while still preserving reduced but positive group differences in some regions.

### ROI-wise predictive performance

To test whether these energy features were associated with treatment outcome, logistic regression was performed separately for each ROI and each control horizon. This produced ROI-by-*T* performance maps for each stimulation representation. To provide a more compact summary, ROI-specific metrics were averaged across all ROIs for each control horizon, yielding horizon-wise performance profiles as shown in Fig 4. AUC was included in these repeated-evaluation summaries as a threshold-free measure of score separation, while balanced accuracy, sensitivity, and specificity were used to characterize the threshold-dependent and class-specific prediction patterns.

**Fig 4.**
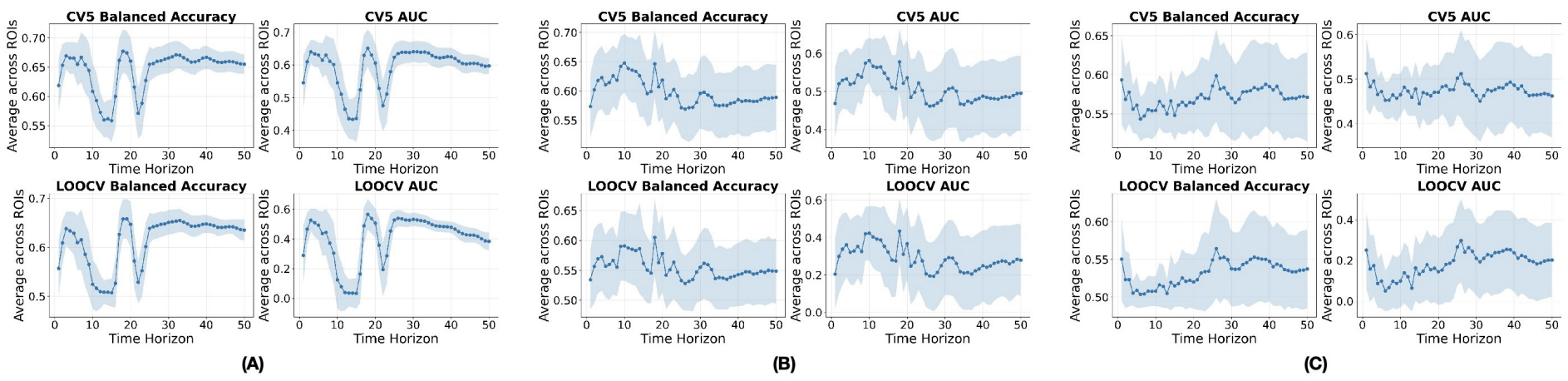
Average predictive performance across all ROIs as a function of control horizon *T* for the three stimulation representations. (A): Multi-contact. (B): Weighted. (C): Non-weighted. In each panel, the top row shows results from stratified five-fold cross-validation (CV5), and the bottom row shows results from leave-one-out cross-validation (LOOCV). The left column shows balanced accuracy, and the right column shows area under the receiver operating characteristic curve (AUC). Blue points show the mean performance across ROIs at each control horizon, and light-blue shading indicates the 95% confidence interval.

These summaries highlight the dependence of predictive performance on the control horizon. Across all stimulation representations, performance varied systematically with *T*, indicating that the timescale of the control problem influenced how informative the resulting energy features were for distinguishing responders from non-responders. This suggests that horizon selection is a meaningful component of the control-energy analysis rather than an arbitrary choice. In the multi-contact representation, this dependence was particularly pronounced, with a relatively weaker band observed around *T* ≈ 10–16 across many ROIs, while adjacent horizons showed stronger performance. This pattern indicates that the discriminative value of control-energy features depends jointly on both anatomical location and the selected time horizon.

However, the form of this horizon-dependent pattern differed across stimulation representations. The multi-contact representation showed the most pronounced horizon-dependent variation in the averaged curves, with clearer local performance elevations around *T* = 3 and again near *T* = 18. The weighted representation showed a broadly similar trend to the multi-contact representation, including local peaks and dips across intermediate horizons, although these variations were less prominent. In contrast, the non-weighted representation showed a smoother profile, with an early decrease at short horizons followed by gradual recovery and a relatively stable pattern across the mid-to-late *T* range. The repeated appearance of structured ROI–*T* patterns across validation settings motivated subsequent bootstrap and label-shuffle analyses to assess their stability and separation from the null.

To further assess the stability of these ROI-averaged trends, repeated-evaluation summaries were examined across CV5 and LOOCV. Because repeated-evaluation summaries reflect variation across train-test partitions rather than uncertainty over the clinical cohort, patient-level bootstrap analysis was used as the main uncertainty estimate for the ROI-wise horizon-dependent results. The label-shuffle analysis was then used to compare the observed class-specific prediction patterns against a class-preserving null model. Because these analyses were designed to evaluate threshold-dependent classification behavior, the following results focus on balanced accuracy, sensitivity, and specificity. The horizon-wise bootstrap and label-shuffle results across all ROI–*T* combinations are summarized in Figs 5 and 6, respectively.

**Fig 5.**
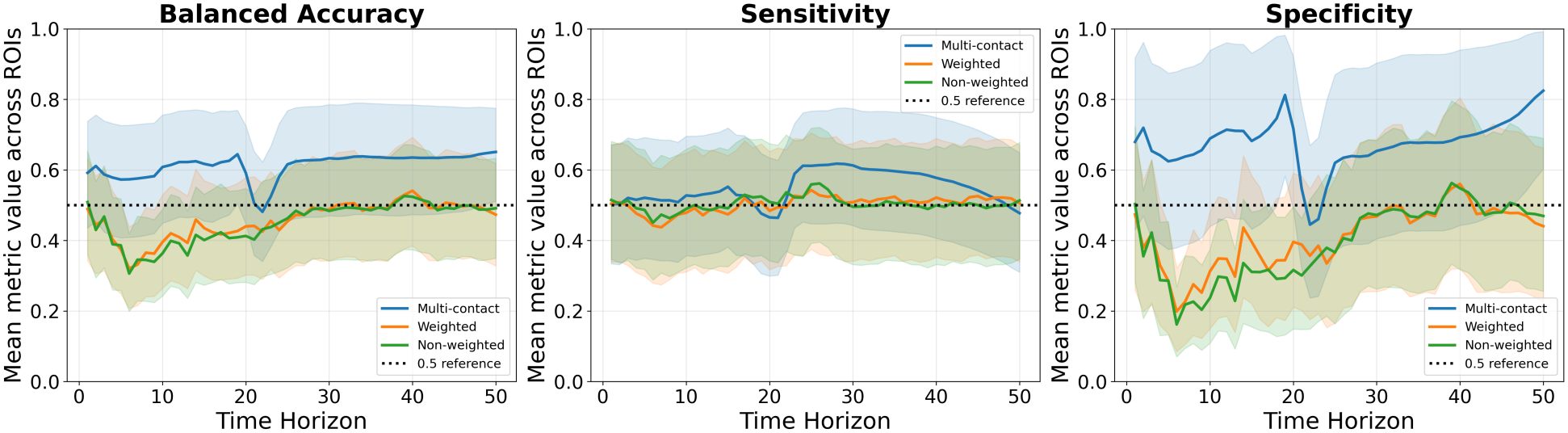
All ROI–*T* patient-level bootstrap analysis for the three stimulation representations. For each control horizon, balanced accuracy, sensitivity, and specificity were computed for every ROI and then averaged across ROIs. Solid curves show the observed mean metric value across ROIs, and shaded regions indicate bootstrap 95% confidence intervals. The multi-contact representation showed a horizon-dependent pattern around the mid-range horizons, including *T* ≈ 18, but the confidence intervals were broad, indicating substantial patient-level uncertainty.

**Fig 6.**
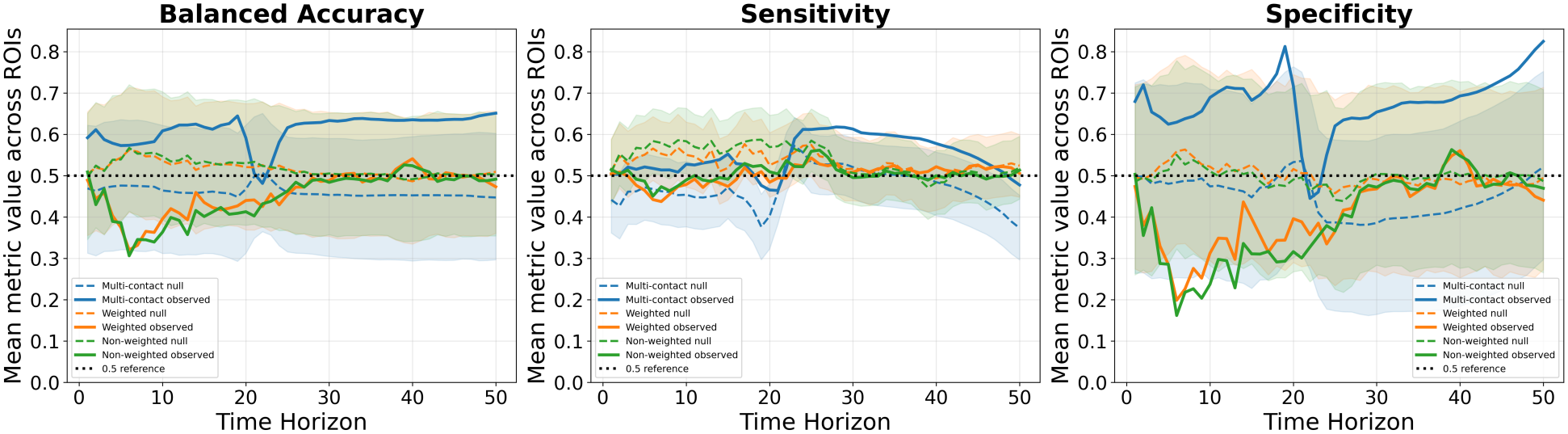
Label-shuffle analysis across all ROI–*T* combinations. For each representation, out-of-fold predictions from the original-label models were kept fixed, while clinical labels were repeatedly shuffled in a class-preserving manner. Solid curves show the observed mean metric value across ROIs, dashed curves show the shuffled-label null mean, and shaded regions indicate the 95% null interval. Around *T* ≈ 18, the multi-contact representation showed clearer observed-null separation for balanced accuracy and specificity than for sensitivity, consistent with a stronger non-responder-related prediction pattern at this horizon.

At *T* = 18, the multi-contact representation produced a mean balanced accuracy of 0.626 across ROIs with a patient-level bootstrap 95% confidence interval of [0.499, 0.780]. A similar value was observed at the adjacent horizon *T* = 19, where mean balanced accuracy reached 0.644 [0.513, 0.774]. In contrast, the weighted and non-weighted representations showed lower mean balanced accuracy at *T* = 18, with values of 0.421 [0.294, 0.555] and 0.407 [0.279, 0.539], respectively. Thus, although the multi-contact point estimates were higher than those of the parcel-level representations, the bootstrap intervals indicate substantial patient-level uncertainty.

The prediction label-shuffle analysis provided a formal null comparison for the horizon-wise ROI-averaged performance profiles. After correction across the tested control horizons, significant observed-null separation was found for the multi-contact representation, but not for the weighted or non-weighted parcel-level representations. Around the candidate mid-range horizons, observed multi-contact balanced accuracy was 0.626 at *T* = 18 compared with a shuffled-label null mean of 0.454 (*p*_FDR_ = 0.0136, *p*_maxT_ = 0.0310), and 0.644 at *T* = 19 compared with a null mean of 0.449 (*p*_FDR_ = 0.0083, *p*_maxT_ = 0.0140).

This observed-null separation was particularly clear for specificity. At *T* = 18, observed multi-contact specificity was 0.746 compared with a null mean of 0.490 (*p*_FDR_ = 0.0136, *p*_maxT_ = 0.0230), and at *T* = 19, observed specificity was 0.812 compared with a null mean of 0.521 (*p*_FDR_ = 0.0083, *p*_maxT_ = 0.0050). Although sensitivity showed FDR-corrected separation at *T* = 18 and *T* = 19, it did not survive max-statistic correction across horizons. The smaller observed-null separation for sensitivity may partly reflect the responder-majority class distribution and the fixed-prediction, class-preserving label-shuffle procedure, which can affect the null behavior of class-specific metrics differently. Accordingly, the strongest corrected evidence at these horizons was observed for balanced accuracy and specificity.

In contrast to the multi-contact representation, the weighted and non-weighted parcel-level representations did not show significant horizon-wise separation from the shuffled-label null after correction. For the weighted representation, the highest ROI-averaged balanced accuracy was 0.541 at *T* = 40, compared with a null mean of 0.486, but this did not survive correction (*p*_FDR_ = 1.000, *p*_maxT_ = 0.774). For the non-weighted representation, the highest ROI-averaged balanced accuracy was 0.526 at *T* = 39, compared with a null mean of 0.491 (*p*_FDR_ = 1.000, *p*_maxT_ = 0.975). Together, these results suggest that the statistically supported observed-null separation was specific to the multi-contact representation, indicating that preserving contact-level stimulation geometry retained response-related information that was reduced by parcel-level averaging.

### Spatial distribution of candidate ROIs

To visualize the anatomical distribution of predictive performance, ROI-wise brain maps were generated at each control horizon. Figs 7 and 8 show the spatial distribution of candidate ROIs at *T* = 3 and *T* = 18, respectively. ROI–*T* pairs were retained only when both sensitivity and specificity exceeded 0.5. This dual-pass criterion was used to identify candidate regions whose threshold-dependent predictions were not driven entirely by one outcome group.

**Fig 7.**
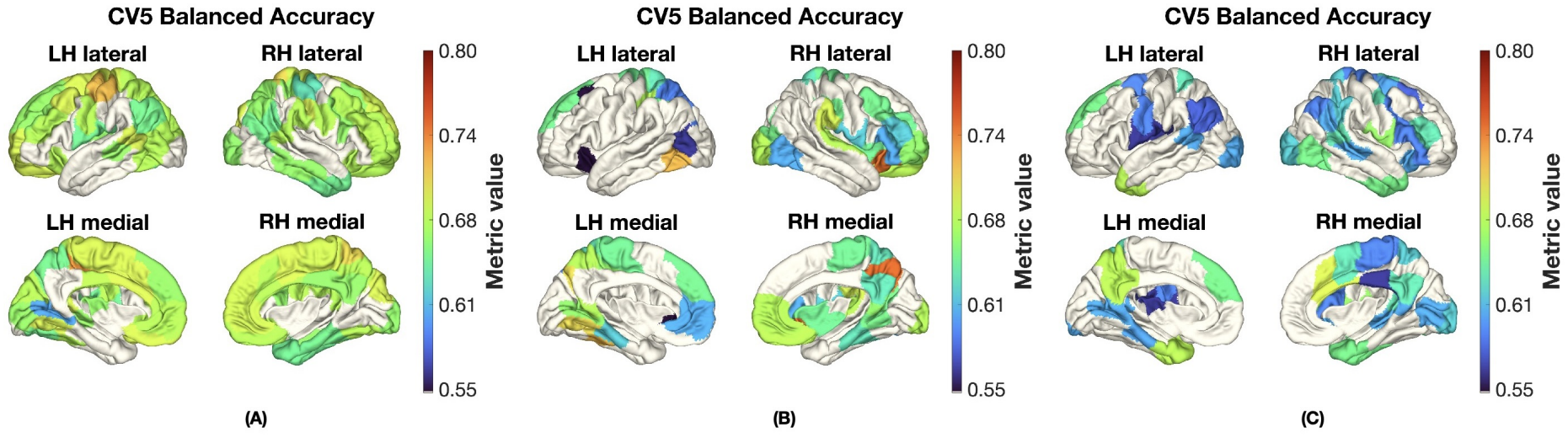
Dual-pass ROI-wise CV5 brain maps at control horizon *T* = 3. A: Multi-contact. B: Weighted. C: Non-weighted. ROIs are shown only when both sensitivity and specificity exceeded 0.5.

**Fig 8.**
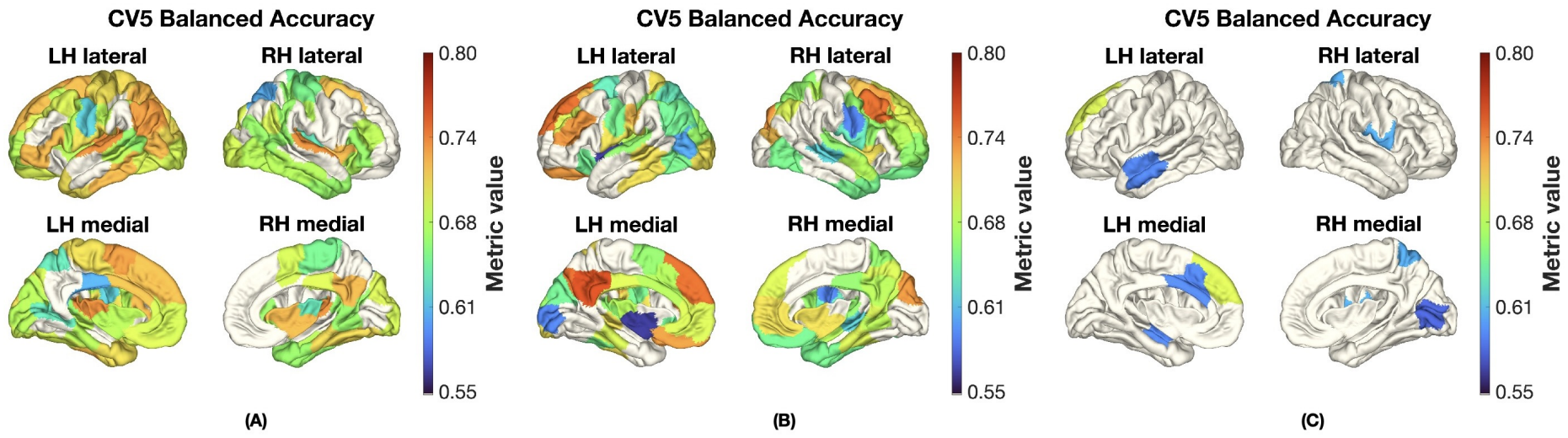
Dual-pass ROI-wise CV5 brain maps at control horizon *T* = 18. A: Multi-contact. B: Weighted. C: Non-weighted. ROIs are shown only when both sensitivity and specificity exceeded 0.5.

The ROI-wise predictive maps showed that treatment-related patterns were not uniformly distributed across the brain. Instead, candidate regions appeared in spatial patterns that depended on both stimulation representation and control horizon. Because the displayed maps were generated using the dual-pass criterion, they should be interpreted as candidate spatial patterns rather than significance-thresholded maps. Therefore, ROI-level fixed-prediction label-shuffle tests were used as an additional statistical assessment.

At *T* = 18, the multi-contact representation showed the strongest spatial support. Eighty ROIs satisfied the dual-pass criterion, and 69 of these also showed nominal ROI-level balanced-accuracy separation from the shuffled-label null (*p <* 0.05). After FDR correction across all ROI–*T* tests within the multi-contact representation, 67 dual-pass ROIs remained significant for balanced accuracy. These ROIs were distributed across multiple networks, including default-mode, salience/ventral-attention, somatomotor, control, dorsal-attention, thalamic, cerebellar, visual, and basal-ganglia regions. In contrast, the weighted and non-weighted representations each retained only 19 dual-pass ROIs at *T* = 18, and although some showed nominal balanced-accuracy separation from the shuffled-label null, none survived FDR correction across ROI–*T* tests.

A similar representation-dependent pattern was observed at *T* = 3. The multi-contact representation retained 123 dual-pass ROIs, of which 49 showed nominal balanced-accuracy separation from the shuffled-label null and 47 survived FDR correction across ROI–*T* tests. By comparison, the weighted and non-weighted representations retained 53 and 58 dual-pass ROIs, respectively, but none survived FDR correction. Together, these results indicate that statistically supported ROI-wise observed-null separation was concentrated primarily in the multi-contact representation, whereas the parcel-level weighted and non-weighted maps should be interpreted as weaker exploratory candidate patterns.

### Whole-brain regularized logistic regression performance

Fig 9 shows whole-brain model performance across control horizons for balanced accuracy, sensitivity, and specificity. Overall, the multi-contact representation showed the strongest performance among the three stimulation representations. Its balanced accuracy peaked at *T* = 3, with a mean balanced accuracy of 0.660 and a 95% interval across repeated evaluations of [0.631, 0.689]. The non-weighted representation showed its highest balanced accuracy at *T* = 26, with a mean of 0.638 and a 95% interval across repeated evaluations of [0.610, 0.666]. In contrast, the weighted representation showed weaker overall performance, reaching its maximum balanced accuracy at *T* = 23, with a mean of 0.592 and a 95% interval across repeated evaluations of [0.562, 0.621]. The sensitivity and specificity curves suggested a horizon-dependent tradeoff: sensitivity was strongest at earlier horizons, particularly for the multi-contact representation at *T* = 3, whereas specificity tended to improve at later horizons.

**Fig 9.**
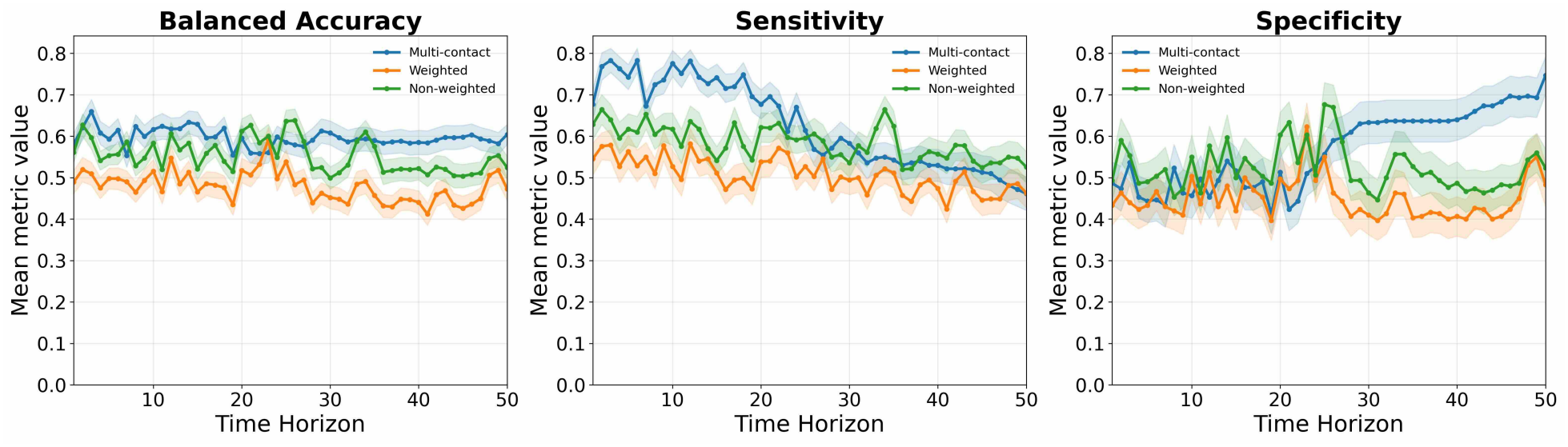
Whole-brain ridge-regularized logistic regression performance across control horizons for the three stimulation representations. Lines show mean performance across 100 repeated stratified train/test splits, and shaded regions indicate 95% intervals across repeated evaluations.

## Discussion

This study examined whether minimum control energy, estimated from healthy-reference brain dynamics and patient-specific stimulation, contains information related to neurostimulation response in epilepsy. Overall, the results showed that control-energy prediction patterns varied systematically across ROIs and control horizons and that some of these patterns were associated with responder status. This is consistent with prior work suggesting that brain network dynamics and controllability properties can capture meaningful aspects of neural function beyond static connectivity [11, 30, 31].

These results add to a growing literature seeking pre-implantation or early predictors of neurostimulation response. For responsive neurostimulation, candidate biomarkers have included ictal intracranial EEG network features recorded before implantation [32], progressive reorganization of interictal functional connectivity during chronic therapy [33], pre-implantation magnetoencephalographic connectivity [34], and the effective or structural connectivity of the stimulated tissue [35, 36]. For vagus nerve stimulation, connectomic profiles derived from diffusion imaging and magnetoencephalography have identified responders in pediatric cohorts [37, 38], and for anterior thalamic deep brain stimulation, the connectivity of the activated tissue volume has been associated with outcome in a small series [39]. A shared theme across these studies is that outcome depends on the network context of the stimulated tissue rather than on its anatomical label alone [1,22]. The present framework is complementary in two respects. First, it requires only electrode contact coordinates and a healthy-reference dynamical model, rather than patient-specific intracranial recordings, diffusion imaging, or long-term device data, which lowers the data burden and makes the approach applicable to retrospective cohorts for which only implant geometry and outcome are available. Second, because the control matrix can be constructed for any hypothetical contact configuration, the same machinery could in principle be used prospectively to compare candidate implant plans, in the spirit of model-based stimulation design proposed in earlier network control work [17, 40, 41]. Whether control-energy features add information beyond existing clinical and connectivity-based predictors was not tested here and remains an open question.

The use of healthy-reference dynamics also connects this work to normative approaches in clinical neuroscience more broadly. Lesion network mapping and connectomic DBS studies have shown that combining group-level normative connectomes with patient-specific lesion or electrode locations can explain symptoms and predict outcomes [21,22,42], and normative modeling frameworks treat individual pathology as a deviation from a reference population [43]. Here, the reference population supplies the state-transition dynamics and the patient supplies the input structure. The cost of this design is that pathological alterations of dynamics in the epileptic brain, which are known to change network controllability over the course of a seizure [13], are not represented. The linear state-space form of the reference model is, however, supported by recent evidence that linear autoregressive models describe macroscopic resting-state fMRI dynamics at least as well as more complex nonlinear alternatives [44, 45], and linear models of this type have been used to relate control energy to cognition and clinical state [46, 47].

A central finding was that predictive performance depended strongly on the control horizon. This indicates that the response relevance of control energy is not fixed, but varies with the modeled horizon over which localized suppression is evaluated. From a control-theoretic perspective, the required energy depends jointly on the intrinsic network dynamics and the time available for control to propagate through the system [12, 15, 48]. At shorter horizons, control must act through more immediate pathways, whereas at longer horizons, indirect and distributed network effects can contribute. In particular, the finite-horizon controllability Gramian accumulates contributions from progressively longer paths between input nodes and the target region as *T* increases [48], so that short horizons emphasize direct access to the queried ROI, whereas longer horizons emphasize its embedding within the wider network [15]. Because the reference models were estimated from fMRI sampled at a repetition time of 1.4 s [19], the horizons examined here correspond to tens of seconds of model time and should not be equated with stimulation pulse timing; the appropriate interpretation is that of a model-internal timescale over which indirect network effects are allowed to accumulate [12]. The observed patterns around *T* = 3 and *T* = 18 therefore suggest that some modeled control horizons may be more informative for distinguishing responders from non-responders. This highlights that horizon selection is not merely a modeling parameter, but a meaningful component of the analysis. At the same time, the weaker band at *T* ≈ 10–16 for the multi-contact representation, bracketed by stronger performance at *T* ≈ 3 and *T* ≈ 18, is not explained by the present analyses, and horizon-specific peaks selected from a 50-horizon sweep are susceptible to selection effects. The max-statistic correction across horizons was included to address this concern, but independent replication of the specific horizons will be needed before they are given mechanistic weight.

The stimulation representation also influenced the observed predictive patterns. The multi-contact representation preserved the full implanted contact geometry and showed the clearest horizon-dependent predictive pattern, although patient-level bootstrap intervals indicated substantial uncertainty. This suggests that the detailed configuration of stimulation access may contain information relevant to treatment response, consistent with studies showing that electrode placement and network context influence neurostimulation outcomes [1, 35, 36]. Although the weighted representation showed horizon-dependent variation resembling the multi-contact curves in the cross-validated summaries, in the ROI-averaged bootstrap and label-shuffle analyses the weighted and non-weighted representations were nearly indistinguishable from one another and neither separated from the shuffled-label null. Retaining parcel-level contact density therefore did not translate into a measurable predictive benefit in this cohort. A likely explanation is structural. In the multi-contact representation each contact contributes a column to *B*, so the controllability Gramian depends on both the number and the spatial arrangement of contacts, and two patients stimulating the same parcels with different numbers of contacts receive different energies. Both parcel-level schemes remove this dependence by averaging single-input energies, and this averaging appears to discard most of the responder-related variance. This observation carries an important corollary: part of the multi-contact signal may reflect the number and spread of implanted contacts, which are determined by device type, surgical plan, and the presumed epileptogenic network, rather than by network dynamics per se. Disentangling these contributions will require explicitly adjusting for contact count and for the group differences in coverage.

The label-shuffle analysis further supported this interpretation by showing that multi-contact control-energy predictions were more aligned with the observed responder labels than expected under class-preserving label reassignment. The strongest observed-null separation was concentrated in the multi-contact representation, particularly for balanced accuracy and specificity, indicating that preserving contact-level stimulation access retained responder-related structure in the control-energy features. Two features of these analyses warrant comment. First, the ROI-averaged balanced accuracy of the parcel-level representations fell below 0.5 at several horizons, including 0.42 and 0.41 at *T* = 18. Below-chance cross-validated accuracy is a recognized phenomenon in small, low-effect-size samples, where the sampling distribution of cross-validated accuracy is wide and asymmetric [49, 50]; it should be read as the absence of a reliable signal rather than as evidence of systematically inverted information. Second, because the cohort was imbalanced (35 responders, 12 non-responders), threshold-dependent metrics are sensitive to the fixed 0.5 decision threshold, which is why balanced accuracy was adopted as the primary metric [51]. That the corrected multi-contact separation was carried mainly by specificity indicates that the energy features were most informative for identifying the minority non-responder group, which is also the clinically more consequential error to avoid when selecting candidates for an invasive therapy.

The ROI-wise spatial maps further suggested that responder-related control-energy patterns were distributed across multiple brain systems rather than confined to a single anatomical locus. One candidate effect was observed in a left hemispheric limbic temporal region, where predictive accuracy remained relatively high across all examined horizons, with both sensitivity and specificity exceeding 0.5. Because this region also showed group differences in local stimulation coverage, this specific regional effect should be interpreted cautiously. The temporal-lobe coverage was markedly higher among non-responders than responders, a pattern consistent with a larger proportion of mesial temporal implants in the non-responder group. Stimulation location within the mesial temporal lobe has itself been linked to RNS outcome [36], so the temporal effect observed here could reflect implant location, underlying epilepsy syndrome, or both, rather than control-energy structure per se.

However, the broader multi-contact spatial pattern was not limited to regions with direct stimulation coverage. At *T* = 18, 67 multi-contact ROIs satisfied the dual-pass criterion and survived FDR correction across ROI–*T* tests for balanced accuracy. Of these, 43 ROIs had no direct stimulation contacts in the contact-count map. These corrected ROIs included distributed cortical and subcortical regions spanning control, default-mode, dorsal-attention, salience/ventral-attention, visual, thalamic, basal-ganglia, and cerebellar systems. The involvement of thalamic, basal-ganglia, and cerebellar parcels is notable because these structures lie outside the cortical coverage and are increasingly recognized as regulators of cortical seizure networks. The thalamus mediates the spread of focal seizures and the impairment of consciousness that accompanies them [52,53], the basal ganglia modulate seizure threshold through their output to thalamus and brainstem [54], and cerebellar output have shown to suppress thalamocortical seizure activity in animal models [55, 56]. Anterior thalamic DBS is itself an established neurostimulation therapy for focal epilepsy [57, 58]. That the energy required to suppress activity originating in these remote subcortical regions carried responder-related information suggests that the features index how well a given implant can reach the subcortical hubs through which focal seizures propagate, rather than merely how close the contacts lie to the queried ROI. Thus, although local stimulation coverage may have contributed to prediction in some regions, the overall spatial pattern was not restricted to directly stimulated regions. Instead, the findings suggest that the interaction between patient-specific stimulation access and healthy-reference brain dynamics produced distributed, horizon-dependent responder-related patterns.

Taken together, these findings suggest that responder *versus* non-responder differences are not explained by a simple global shift in control energy. Rather, the observed patterns depended on stimulation representation, anatomical location, and the modeled control horizon. In this framework, control energy provides a systems-level measure of how effectively available stimulation inputs can influence specific brain regions under the modeled dynamics, offering an interpretable way to relate stimulation access to large-scale network behavior. The whole-brain regularized logistic regression analysis provided an additional test of whether responder-related information was present in the distributed control-energy pattern across the full atlas. Unlike the ROI-wise analysis, which evaluated each region independently, the whole-brain model allowed all ROI energy features to contribute jointly to responder prediction. Across control horizons, balanced accuracy remained relatively stable because sensitivity and specificity showed opposing trends. Earlier horizons generally favored sensitivity, whereas specificity tended to improve at later horizons. Because balanced accuracy is the average of sensitivity and specificity, these opposing changes produced a comparatively stable overall balanced accuracy across the control horizon. The intervals reported for this analysis reflect variability across repeated train/test evaluations rather than uncertainty over the clinical population. Therefore, they should be interpreted as stability summaries. Population-level uncertainty for a cohort of 47 is considerably wider than these intervals suggest [50], and the whole-brain results should be read against established recommendations for reporting predictive models in small clinical samples [59].

Several limitations should be considered. First, the dynamical model was linear and time-invariant, whereas epileptic brain activity is nonlinear, state-dependent, and temporally complex. Although linear models provide a tractable and interpretable approximation, they may not capture important aspects of seizure dynamics. Recent comparisons indicate that linear models are an appropriate first approximation for macroscopic resting-state dynamics [44], but ictal dynamics constitute a different regime, and data-driven nonlinear individualized models now exist that could be used to relax this assumption [60]. Relatedly, the localized-suppression control task should be interpreted as a stylized probe of regional suppressibility rather than a direct simulation of seizure termination. The one-hot initial state and zero target provide a systematic way to query how efficiently each ROI can be suppressed under the modeled dynamics, but they do not represent the full spatiotemporal structure of seizure onset, propagation, or closed-loop neurostimulation. Therefore, the responder-related patterns observed here should be interpreted as evidence that stimulation geometry interacts with reference brain dynamics in a way that may be relevant to seizure-network modulation, rather than as a direct estimate of the energy required to suppress a clinical seizure.

Second, control energy is a model-derived quantity rather than a direct physiological measurement, and its interpretation depends on assumptions about the healthy-reference dynamical model, stimulation representation, and state definitions. Third, the clinical dataset was modest and imbalanced, and the predictive analysis was designed as a screening framework rather than an optimized classifier, limiting immediate clinical applicability. This limitation was reflected in the patient-level bootstrap analysis, where intervals around the *T* ≈ 18 multi-contact result were broad and approached chance at the lower bound. These results should therefore be interpreted as exploratory evidence of structured horizon-dependent prediction rather than definitive classification performance.

This limitation is especially important for the whole-brain ridge logistic regression analysis, where 156 ROI-level predictors were included in a relatively small cohort. Although ridge regularization reduced coefficient instability and helped limit overfitting, the resulting whole-brain model should be interpreted as an exploratory multivariate test of response-related structure rather than a deployable clinical prediction model. Fourth, the stimulation representation encoded only where stimulation could enter the system. Device type, stimulation amplitude, frequency, pulse width, duty cycle, and the detection settings of responsive devices were not modeled, although these parameters differ substantially across therapies and are known to influence outcome [10, 61]. The 8 mm contact-to-parcel assignment and the 156-parcel resolution also impose a coarse spatial granularity on the input matrix. Fifth, as discussed above, the multi-contact representation is sensitive to the number of retained contacts, and contact count was not included as a covariate in the predictive models. Sixth, responder status was defined at a single threshold (≥ 50% seizure reduction and ILAE outcome class 4 or better [62]); response to neurostimulation accrues over years [58, 63, 64], so the time point at which outcome was assessed and the duration of follow-up could affect the labels. Seventh, the healthy-reference cohort comprised 26 participants selected by protocol overlap rather than by matching to the clinical cohort, and the extent to which the reference dynamics generalize across age, scanner, and acquisition is unknown. Finally, the analysis evaluated 156 ROIs × 50 horizons × 3 representations; although FDR and max-statistic corrections were applied, the breadth of this search means that the specific horizons and regions highlighted here require confirmation in an independent cohort.

Despite these limitations, the findings suggest that regional control-energy features contain structured responder-related information. Future work should validate these findings in larger and more diverse cohorts, evaluate which brain regions most consistently contribute to responder-related control-energy patterns, and examine the relevance of these regions to epilepsy and neurostimulation response. In addition, future studies should explore nonlinear or time-varying dynamical models using patient-specific brain dynamics and investigate whether individualized control horizons and stimulation configurations can support more personalized neurostimulation strategies. Natural extensions include estimating patient-specific dynamics from pre-implantation intracranial recordings where such data exist [13, 40], combining control-energy features with existing electrophysiological and connectivity-based biomarkers [32–34], and testing whether control energy computed for candidate implant plans before surgery relates to subsequent outcome, which would move the framework from retrospective association toward prospective planning [1, 17].

## Conclusion

This study developed a control-based framework to examine neurostimulation response in epilepsy by combining healthy-reference brain dynamics with patient-specific stimulation access. Using minimum control energy as the primary predictive feature, the analysis identified structured spatial and horizon-dependent patterns associated with responder status.

Three key findings emerged. First, predictive performance varied across the control horizon, indicating that the modeled timescale of the control problem influenced how informative the resulting energy features were for distinguishing responders from non-responders. Second, the multi-contact stimulation representation produced the strongest and most consistent predictive patterns, indicating that preserving contact-level stimulation access retained response-related structure that was reduced by parcel-level averaging. Third, region-wise analyses showed that candidate responder-related patterns were spatially distributed rather than confined to a single region, consistent with an interaction between patient-specific stimulation access and large-scale brain dynamics across different modeled control horizons.

Overall, these findings support minimum control energy as an interpretable, model-based feature for exploring variability in neurostimulation response. Control-energy features derived from healthy-reference dynamics and patient-specific stimulation access captured structured responder-related patterns, particularly when contact-level stimulation information was preserved. However, these findings should be interpreted as exploratory given the modest and imbalanced cohort, broad patient-level uncertainty, and multiple-comparison burden across regions, horizons, and stimulation representations. Future studies with larger cohorts and independent validation will be needed to determine whether these control-energy features generalize and whether they can eventually contribute to personalized neurostimulation planning.

## Data Availability

All data produced in the present study are available upon reasonable request to the authors

## Data Availability

The clinical data used in this study were collected from existing patient records under protocol STUDY00004127, which was approved by the University of Kansas Medical Center (KUMC) Institutional Review Board. The approval included a waiver of HIPAA authorization and a waiver or alteration of the informed consent process. To protect participant confidentiality, access to patient-level electrode contact data and associated clinical response labels requires KUMC approval. Researchers may direct requests to the corresponding author, who can coordinate with KUMC.

The original resting-state fMRI data for the healthy-reference models are publicly available through the LEMON protocol of the MPI-Leipzig Mind-Brain-Body dataset on OpenNeuro (ds000221) at https://doi.org/10.18112/openneuro.ds000221.v1.0.0. Researchers may request the preprocessed LEMON time series used in this study from the corresponding author.

The analysis code is available in the GitHub release v1.0.0.

## Supporting information

**S1 File. Supplementary methods and analyses**. Additional methodological details, data summaries, healthy-reference model diagnostics, ROI-wise repeated cross-validation heatmaps, and resampling analyses supporting the main manuscript.

**S1 Table**. Atlas parcel labels and network assignments for the 156-parcel brain atlas.

