## Supplementary material for "Normative control-energy models reveal network mechanisms of neurostimulation response": S1 File

#### Overview

This supplement provides additional methodological detail for the control-energy analysis used to predict neurostimulation response in epilepsy. The main analysis estimated region-specific minimum control energy under healthy-reference brain dynamics and patient-specific stimulation access patterns. The supplemental material expands on the normative dynamic model estimation, electrode-to-parcel mapping, stimulation matrix construction, control-energy computation, model evaluation, bootstrap uncertainty analysis, and label-shuffle null testing.

#### 1 Data Summary

##### 1.1 Normative reference dynamics

Healthy-reference brain dynamics were estimated from resting-state functional MRI time series from 26 healthy participants. Each time series was represented in a 156-region atlas consisting of cortical and subcortical parcels. In the uploaded example time series, each subject-level matrix contained 657 time points and 156 parcel-level signals.

##### 1.2 Clinical neurostimulation cohort

The clinical cohort used for the contact-based stimulation-access analysis included 47 epilepsy patients with implanted stimulation contacts. Of these, 35 patients were classified as responders and 12 as non-responders. The cohort included 324 total contacts, with a median of 8 contacts per patient. 261 contacts were marked as cortical. Table A summarizes the main data components.

Table A: Summary of input data used in the supplemental methods description. Counts are based on the available contact and atlas files used to construct this supplement.

| Component | Summary |
| --- | --- |
| Normative reference subjects | 26 healthy participants |
| Atlas resolution | 156 parcels |
| Example normative time series | 657 time points $\times$ 156 parcels |
| Clinical patients in contact file | 47 patients |
| Responder / non-responder count | 35 / 12 |
| Total stimulation contacts | 324 contacts |
| Contacts per patient | Mean 6.89; median 8; range 1–12 |
| Cortical contacts | 261 / 324 |

### 2 Atlas and ROI Ordering

All imaging and stimulation-access features were represented in a common 156-parcel atlas space. The atlas label file named ”S1 Table.csv” contained parcel indices, parcel labels, network labels, and atlas metadata. The time-series matrix columns were ordered according to these atlas labels. This common ordering was used to ensure that the rows and columns of the dynamic matrix $\mathbf{A}$, the rows of the stimulation matrix $\mathbf{B}$, and the region-specific control-energy features referred to the same brain regions.

Before constructing the patient-specific stimulation matrices, we assigned electrode contacts to atlas parcels using their MNI-space coordinates. Patient-specific stimulation access was then encoded as a matrix in the 156-parcel atlas space, with rows corresponding to atlas regions and columns corresponding to stimulation inputs. The Data Availability statement in the main article describes how to request the underlying contact data.

### 3 Healthy-Reference Linear Dynamics

For each healthy reference subject, parcel-level resting-state activity was modeled using a linear discrete-time dynamical system,

$$x_{t+1} = Ax_t + w_t, \qquad w_t \sim \mathcal{N}(0, Q), \tag{1}$$

$$y_t = Cx_t + v_t, \qquad v_t \sim \mathcal{N}(0, R), \tag{2}$$

where $x_t \in \mathbb{R}^N$ denotes the neural activity state across $N = 156$ atlas parcels at time $t$, $\mathbf{A} \in \mathbb{R}^{N \times N}$ is the subject-specific state-transition matrix, and $\mathbf{w}_t$ represents residual process noise. The matrix $\mathbf{A}$ was estimated separately for each healthy reference subject using a linear dynamical-system fitting procedure with expectation-maximization and Kalman smoothing. This produced 26 healthy-reference $\mathbf{A}$ matrices, which were subsequently used to define the reference dynamics for the control-energy calculations.

Residual diagnostics were computed after fitting the healthy-reference dynamics matrices to assess numerical stability and model adequacy before applying the matrices to the clinical stimulation-access analysis. Subject-level fit summaries included the number of parcels, number of time points, spectral radius of $\mathbf{A}$, root-mean-square error, coefficient of determination, baseline reconstruction-error comparisons, log-likelihood per time step, and innovation-based summary statistics. Additional residual summaries included global process-residual and observation-residual root-mean-square values, mean absolute residuals, maximum absolute residuals, and summary statistics for the fitted process and observation noise covariance matrices. ROI-level residual summaries were computed both at the subject-by-ROI level and after averaging across the 26 healthy reference subjects.

Across the 26 healthy reference subjects, all fitted state-transition matrices had spectral radius below one, with a mean spectral radius of 0.885 and a range of 0.862–0.916. This indicates that the estimated discrete-time systems were stable. The fitted models achieved a mean root-mean-square error of 0.587 and a mean coefficient of determination of 0.654. The EM-fitted model also had lower reconstruction error than both the zero-state baseline and the identity-state baseline for all 26 subjects. Innovation summaries were small in magnitude, with a mean absolute innovation value of 0.003 and a mean absolute lag-1 innovation autocorrelation of 0.030, suggesting that the fitted models captured a meaningful portion of the temporal structure in the resting-state time series.

Subject-level residual summaries showed that process residuals were larger than observation residuals, with mean global root-mean-square values of 0.535 and 0.228, respectively. Mean absolute residuals showed a similar pattern, with average process and observation residual magnitudes of 0.415 and 0.178, respectively. The fitted process-noise covariance matrices also had larger average diagonal values than the observation-noise covariance matrices, with mean diagonal values of 0.292 for Q and 0.055 for R. ROI-level summaries showed spatial variation in residual magnitude across parcels. Across the 156 parcels, mean process-residual root-mean-square values ranged from 0.379 to 0.722, while mean observation-residual root-mean-square values ranged from 0.138 to 0.291.

##### 3.1 ROI-wise repeated cross-validation heatmaps

In addition to summarizing performance across control horizons, ROI-wise heatmaps were generated to visualize how prediction accuracy varied across atlas parcels. These heatmaps were based on the 100 repeated stratified five-fold cross-validation analysis. For each ROI and control horizon, model performance was averaged across repeated train-test partitions. This provided a visual summary of whether prediction performance was concentrated in specific regions, varied across control horizons, or appeared broadly distributed across the atlas.

Heatmap visualization was used instead of cortical surface brain mapping because the 156-parcel atlas included both cortical and subcortical parcels. Since subcortical regions could not be reliably represented on cortical surface maps, surface-based visualization would have excluded or misrepresented part of the atlas. The heatmap format allowed all 156 ROIs, including both cortical and subcortical parcels, to be displayed consistently for each stimulation-access representation.

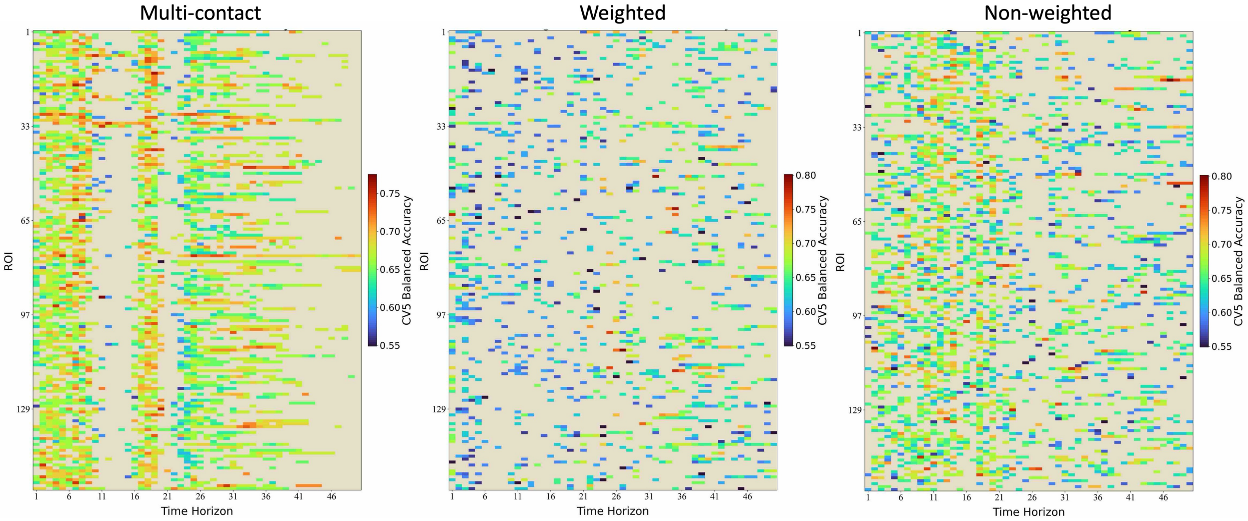


Figure A: ROI-wise repeated cross-validation accuracy heatmaps. Rows correspond to atlas parcels and columns correspond to control horizons. Each heatmap entry represents model performance averaged across 100 repeated stratified five-fold cross-validation runs for a given ROI and control horizon. Heatmaps are shown for the stimulation-access representations evaluated in this study. This visualization was used instead of cortical surface brain maps to ensure that both cortical and subcortical parcels in the 156-parcel atlas were represented consistently.

#### 4 Cross-Validation and Resampling

Two cross-validation settings were used to evaluate the response-prediction models. Leave-one-subject-out cross-validation provided a patient-level evaluation in which each patient was held out once. Stratified five-fold cross-validation was also used, with folds constructed to preserve the responder/non-responder class balance as much as possible within each split.

To reduce dependence on any single five-fold partition, the stratified five-fold procedure was repeated 100 times using different random fold assignments. For each repetition, model performance was computed on held-out folds and then summarized across repetitions. This repeated cross-validation procedure provided a more stable estimate of model performance than a single five-fold split by averaging over multiple possible train-test partitions. Figure B summarizes the 100 repeated stratified five-fold cross-validation analysis.

However, repeated cross-validation alone does not fully quantify uncertainty in the patient cohort or establish whether the observed performance is greater than expected under chance label assignments. The 100 repeated five-fold estimates are not independent samples from the underlying patient population, because the same patients appear across repeated splits. Therefore, repeated cross-validation is useful for reducing

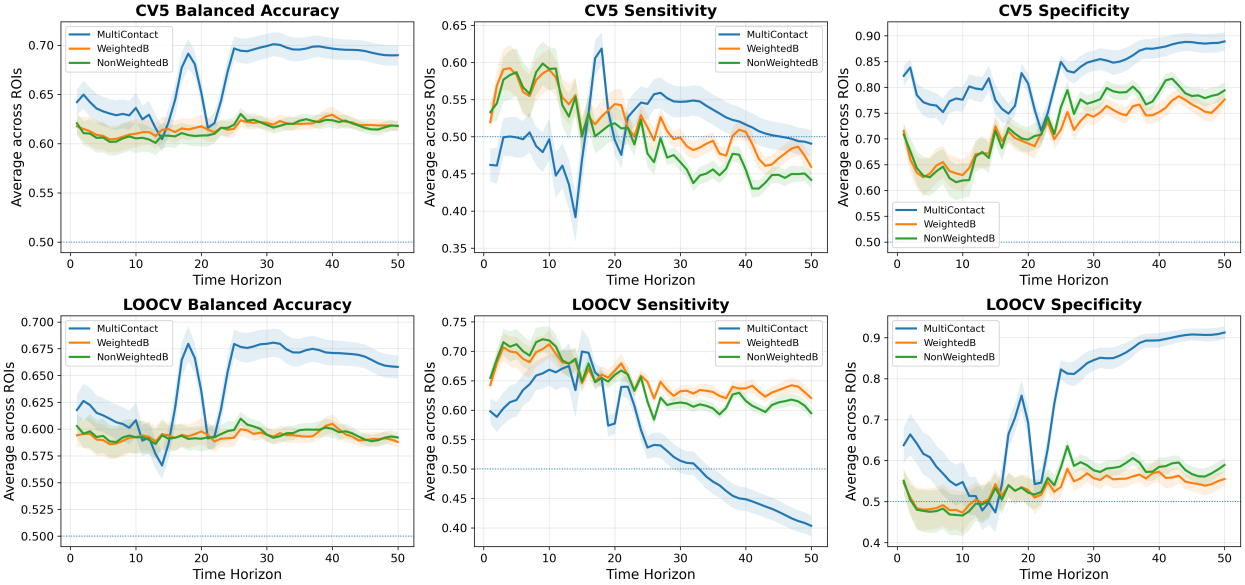



Figure B: ROI-averaged predictive performance across control horizons for repeated stratified five-fold cross-validation (CV5, top row) and leave-one-subject-out cross-validation (LOOCV, bottom row). From left to right, the columns show balanced accuracy, sensitivity, and specificity for the multi-contact, weighted, and non-weighted stimulation-access representations. For CV5, performance was averaged over 100 runs for each ROI. Solid lines show the mean across ROIs, and shaded bands indicate variability across ROIs.

fold-assignment variability, but it is not sufficient by itself as a statistical uncertainty analysis or null-hypothesis test.

For this reason, patient-level bootstrap resampling and label-shuffle null analyses were performed in addition to repeated cross-validation. The bootstrap analysis resampled patients with replacement to estimate uncertainty in balanced accuracy, sensitivity, and specificity, providing empirical confidence intervals that reflect variability due to the finite clinical cohort. For the label-shuffle analysis, out-of-fold predictions obtained from models fit using the original clinical labels were kept fixed, while the response labels were repeatedly reassigned in a class-preserving manner. This generated null distributions of balanced accuracy, sensitivity, and specificity representing the performance expected under chance alignment between the fixed model predictions and clinical outcome labels. Together, the bootstrap and label-shuffle analyses provided complementary information: the bootstrap quantified patient-level uncertainty around the observed performance, whereas the label-shuffle analysis assessed whether the observed prediction metrics showed greater alignment with the true responder labels than expected under class-preserving label reassignment.

For each split or resampling iteration, all preprocessing steps that could learn from the data, including feature standardization and model fitting, were performed within the training set only. The learned preprocessing parameters and fitted model were then applied to the held-out subject or held-out fold. This procedure was repeated independently for each ROI, each control horizon, and each stimulation-access representation.
